# Evolution of Patient Safety Culture Among Nursing Staff in Intensive Care and Emergency Departments in Belgian Hospitals (2005-2024)

**DOI:** 10.64898/2026.12.18.26370881

**Authors:** Isabelle Hauke, Marlies Claesen, Jimmy Komalech, Ward Schrooten

## Abstract

**Background:** Patient safety culture is a key determinant of safe healthcare delivery, particularly in high-risk environments such as intensive care units and emergency departments. This study aims to explore the influence of perceived management support and staffing levels on overall patient safety perceptions and the frequency of event reporting over time.

**Methods:** This repeated cross-sectional study examined temporal trends in patient safety culture among nursing staff in Belgian intensive care units and emergency departments between 2005 and 2024. Data were collected through a national patient safety initiative using the validated Hospital Survey on Patient Safety Culture. Responses from 11,615 nurses, head nurses, and nurse aides across 106 acute care hospitals were analysed. Five time periods were defined. Mixed-effects logistic regression models assessed predictors of overall PS perception and frequency of Event reporting, accounting for hospital-level clustering.

**Results:** Substantial improvements were observed over time in Management support for patient safety (+22 percentage points), Supervisor expectations (+19 pp) and Overall safety perception (+17 pp). Perceived staffing adequacy significantly predicted positive Safety perception (OR = 2.33), but was not associated with Event reporting. In contrast, Management support was associated with both outcomes. Event reporting declined by 6 percentage points over time despite improvements in other patient safety culture dimensions. Intensive care unit staff consistently reported more positive safety culture scores than emergency department staff, with emergency departments personnel having lower odds of positive safety perception (OR = 0.48) and reporting (OR = 0.80). Considerable hospital-level variation was observed.

**Conclusion:** Although patient safety culture in Belgian intensive care units and emergency departments improved over two decades, the frequency of event reporting declined, suggesting a disconnect between safety perceptions and reporting behaviour. These findings highlight the need for targeted strategies investing in patient safety culture with particular attention to event reporting systems, the unique challenges facing emergency departments, and the distinct mechanisms driving safety perceptions.

## 1 Introduction

Patient safety culture (PSC) is an important determinant of healthcare quality and patient outcomes^1^. A positive safety culture promotes open communication, teamwork, learning from errors, and continuous improvement, whereas deficiencies are associated with adverse events, reduced staff well-being, and lower quality of care^2-4^. Monitoring and improving PSC is therefore a key objective for healthcare organisations.

The Hospital Survey on Patient Safety Culture (HSOPSC) is a validated instrument to assess safety and has been widely implemented. It enables benchmarking across hospitals and overtime, supporting both local improvement initiatives and national policy evaluation^5^.

Intensive care units (ICUs) and emergency departments (EDs) are complex, high-risk environments where adverse events, including medication errors and communication failures, are more common than in other hospital departments^3^,^4^,^6^,^7^. These risks are compounded by inadequate staffing, communication barriers, and workflow interruptions^9^. Previous research has also identified substantial variation in safety perceptions, with insufficient staffing and management support contributing to safety concerns^5^. Despite some improvements in PSC over time, challenges persist in acute care settings, where rapid decision-making and teamwork are essential^10^,^11^.

Although PSC has been widely studied, most research relies on cross-sectional assessments. Evidence on long-term trends remains limited, particularly at national level and within specific clinical settings such as ICUs and EDs. Moreover, reported changes vary across safety dimensions and care settings, highlighting the value of repeated measurements to identify sustained improvements and persistent challenges.

Belgium has conducted repeated hospital-wide PSC measurements for more than two decades, offering a unique opportunity to examine long-term developments. Using national survey data collected between 2005 and 2024, this study examines temporal changes in PSC among nursing staff in ICUs and EDs and compares perceptions between these settings.

This study aimed to examine long-term trends in PSC among nursing staff in Belgian ICUs and EDs between 2005 and 2024, compare safety culture perceptions between both settings, and investigate the associations of perceived staffing adequacy and management support with overall safety perceptions and event reporting.

## 2 Methods

### 2.1 Study design, setting and participants

This repeated cross-sectional study examined the evolution of patient safety culture (PSC) among nursing staff working in intensive care units (ICUs) and emergency departments (EDs) of Belgian acute care hospitals between 2005 and 2024. Data were obtained through a national patient safety improvement initiative funded and coordinated by the Belgian Federal Government, with survey administration and benchmarking performed by Hasselt University. Participants were nurses, head nurses and nurse aides working in ICUs or EDs in Flanders, Wallonia and Brussels. Participating hospitals distributed the survey electronically or on paper using standardised procedures during a 13-week collection period. Hospital-level scores required at least 10 responses per hospital and measurement period^12^. Although the survey was distributed to hospital staff more broadly, this analysis was restricted to nursing staff to ensure comparability across measurement periods and focus on professionals with sustained patient contact. Restricting the analysis to a homogeneous professional group reduced confounding by professional role, as physicians and other staff experience different work environments, reporting structures, and organizational pressures. This approach is consistent with previous Belgian HSOPSC studies, facilitating comparison with existing national evidence^5,13^. This restriction is acknowledged as a limitation, as findings may not be generalizable to all healthcare professionals. Individual nursing response rates could not be calculated because the number of eligible nurses per hospital and department was not consistently available.

### 2.2 Instrument

PSC was measured using HSOPSC version 1, a validated instrument developed by the Agency for Healthcare Research and Quality (AHRQ). The Dutch and French validated versions were used. The HSOPSC contains 42 items measuring 12 dimensions of patient safety culture, using a 5-point Likert scale ranging from 1 (strongly disagree/never) to 5 (strongly agree/always).

### 2.3 Data processing

Negatively worded items (A5, A7, A8, A10, A12, A14, A15, A16, A17, C6, F2, F3, F5, F6, F7, F9, F11) were reverse-coded so that higher scores consistently represented more positive perceptions of PSC. Dimension scores were calculated as the means of all included items for each respondent. Following AHRQ guidelines, dimension scores were dichotomized: scores above 3 (the neutral midpoint) were classified as “positive toward patient safety,” while scores of 3 or below were classified as “negative toward patient safety.”

### 2.4 Time periods

Five measurement periods were defined as a categorical variable representing successive survey waves: 2005–2008, 2009–2014, 2015–2019, 2020–2021, and 2022–2024. The shorter intervals in recent years reflect disruptions related to the COVID-19 pandemic. Years were grouped into periods to stabilize estimates, as some years had small sample sizes (e.g., 2012: *N* = 51; 2017: *N* = 57, where N denotes the number of respondents).

### 2.5 Statistical analysis

All analyses were conducted using R version 4.2.1 (Appendix A). Descriptive statistics were used to summarize respondent and organizational characteristics. Pearson correlation coefficients were calculated to assess associations between patient safety culture dimensions. In accordance with AHRQ recommendations, absolute differences of at least 5 percentage points were considered clinically meaningful^12^.

To assess hospital-level clustering, intraclass correlation coefficients (ICCs) were estimated using null mixed-effects logistic regression models with hospital specified as a random effect. Design effects were calculated to evaluate the impact of clustering on effective sample size. We classified ICCs as follows: *<* 0.05 weak, 0.05–0.10 moderate, 0.10–0.15 substantial, and ≥ 0.15 strong clustering^14^. Even moderate ICCs (0.05–0.10) indicate meaningful between-hospital variance, thereby justifying the use of hierarchical modelling. Design effects were calculated to determine effective sample sizes.

Mixed-effects logistic regression models were fitted to identify predictors of Overall safety perception (O01) and Frequency of event reporting (O02). Consistent with the study objectives and prior evidence identifying staffing and management support as critical factors influencing safety culture in acute care settings^5,9^, fixed effects included Perceived staffing adequacy (D07_pos), Management support for patient safety (D08_pos), department (ICU vs. ED), staff position, and time period, with hospital included as a random intercept. Model fit was evaluated using marginal *R*^2^ (variance explained by fixed effects) and conditional *R*^2^ (variance explained by both fixed and random effects^15^. Interaction between perceived staffing adequacy and department was assessed using likelihood ratio tests. Odds ratios (OR) with 95% confidence intervals were reported.

Sensitivity analyses restricted the sample to hospitals participating in at least two measurement periods to distinguish temporal trends from potential effects of differential hospital participation.

### 2.6 Ethical considerations

The questionnaires were anonymous and collected as part of a national quality improvement initiative. The Institutional Review Board of Hasselt University determined that formal ethics approval was not required because only anonymous survey data were collected and analysed. No identifiable personal information was available to the researchers.

## 3 Results

### 3.1 Sample characteristics

A total of 11,615 nursing staff from 106 Belgian acute care hospitals participated. Most were nurses (90.2%), while 6.2% were head nurses and 3.6% nurse aides. Overall, 63.5% worked in ICUs and 36.5% in EDs. Respondents were from Flanders (64.9%), Wallonia (26.9%) and Brussels (8.2%). Participation was substantially lower in the two most recent periods (Table 1).

**Table 1:**
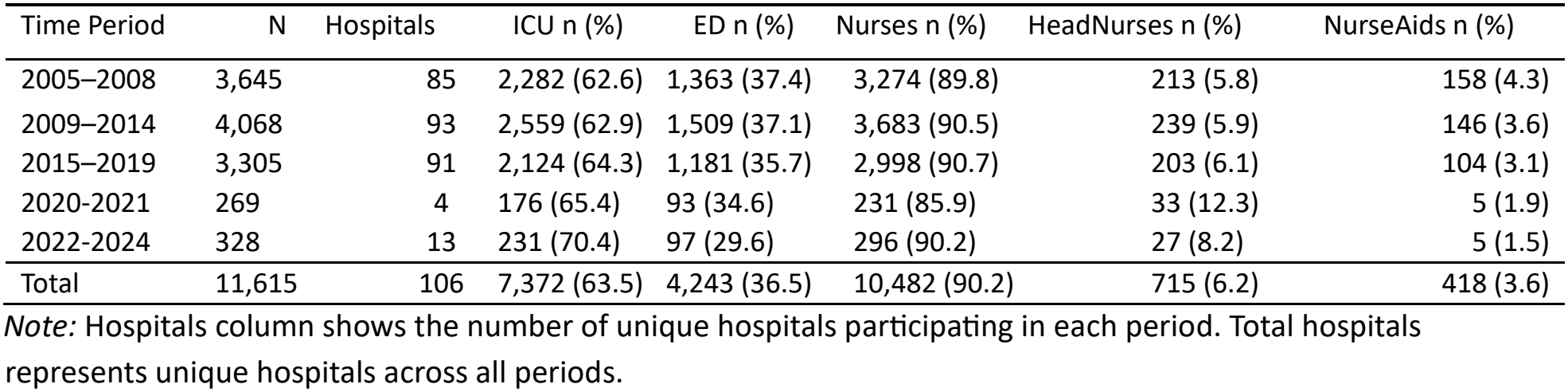
Sample characteristics by time period.

| Time Period | N | Hospitals | ICU n (%) | ED n (%) | Nurses n (%) | HeadNurses n (%) | NurseAids n (%) |
|---|---|---|---|---|---|---|---|
| 2005–2008 | 3,645 | 85 | 2,282 (62.6) | 1,363 (37.4) | 3,274 (89.8) | 213 (5.8) | 158 (4.3) |
| 2009–2014 | 4,068 | 93 | 2,559 (62.9) | 1,509 (37.1) | 3,683 (90.5) | 239 (5.9) | 146 (3.6) |
| 2015–2019 | 3,305 | 91 | 2,124 (64.3) | 1,181 (35.7) | 2,998 (90.7) | 203 (6.1) | 104 (3.1) |
| 2020-2021 | 269 | 4 | 176 (65.4) | 93 (34.6) | 231 (85.9) | 33 (12.3) | 5 (1.9) |
| 2022-2024 | 328 | 13 | 231 (70.4) | 97 (29.6) | 296 (90.2) | 27 (8.2) | 5 (1.5) |
| Total | 11,615 | 106 | 7,372 (63.5) | 4,243 (36.5) | 10,482 (90.2) | 715 (6.2) | 418 (3.6) |

*Note:* Hospitals column shows the number of unique hospitals participating in each period. Total hospitals represents unique hospitals across all periods.

### 3.2 Hospital-level clustering

ICCs ranged from 0.034 for Frequency of event reporting (O02) to 0.128 for Supervisor expectations (D01). The highest clustering was observed for D01 (0.128), Overall Safety perception (O01; 0.117) and Teamwork within units (D03; 0.101). The mean ICC was 0.071 and the average design effect was 8.7, supporting the use of mixed-effects models. Dimension-specific estimates are provided in Supplementary Table S1.

### 3.3 Dimension score distributions and temporal trends

Mean dimension scores ranged from 2.94 for Frequency of event reporting (O02) to 3.66 for Teamwork within units (D03). Perceived staffing adequacy (D07), Management support (D08) and Frequency of event reporting remained below the neutral midpoint.

Between 2005–2008 and 2022–2024, Management support increased by 22 percentage points, Supervisor expectations by 19 points and Overall Safety perception by 17 points. Feedback about error increased by 13 points and perceived staffing adequacy by 11 points. In contrast, positive Frequency of event reporting decreased by 6 points (Figure 1). Sensitivity analyses restricted to hospitals participating in at least two periods showed similar trends.

**Figure 1:**
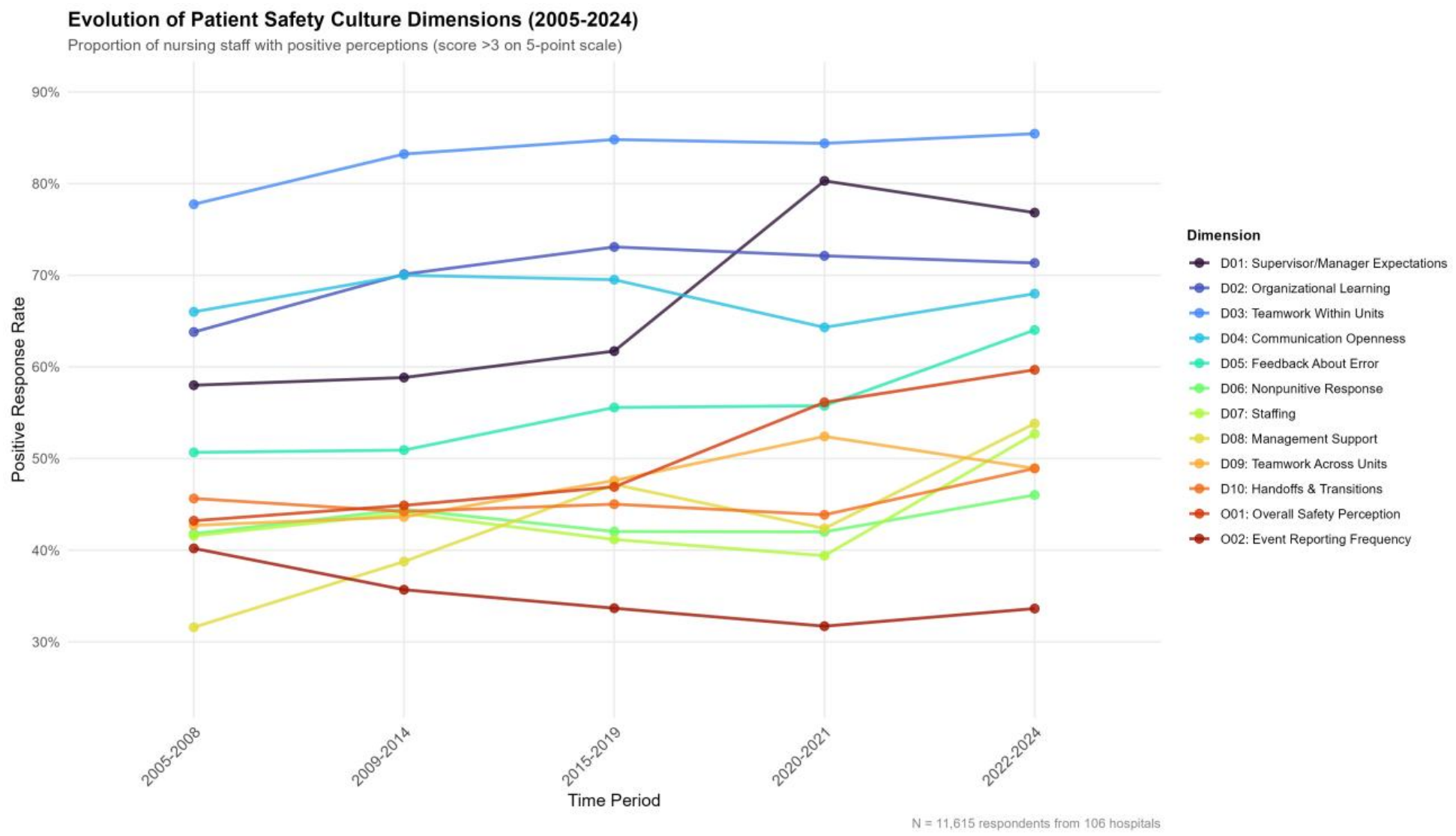
Evolution of key PSC dimensions (2005–2024). *Note: Trends are unadjusted*.

### 3.4 Department differences

ICU staff reported higher positive scores than ED staff across all 12 dimensions. The largest differences concerned Overall safety perception (52% vs 34%), Perceived staffing adequacy (48% vs 33%) and Teamwork across units (50% vs 36%). Ten dimensions showed differences of at least five percentage points. The gap persisted across measurement periods (Figure 2).

**Figure 2:**
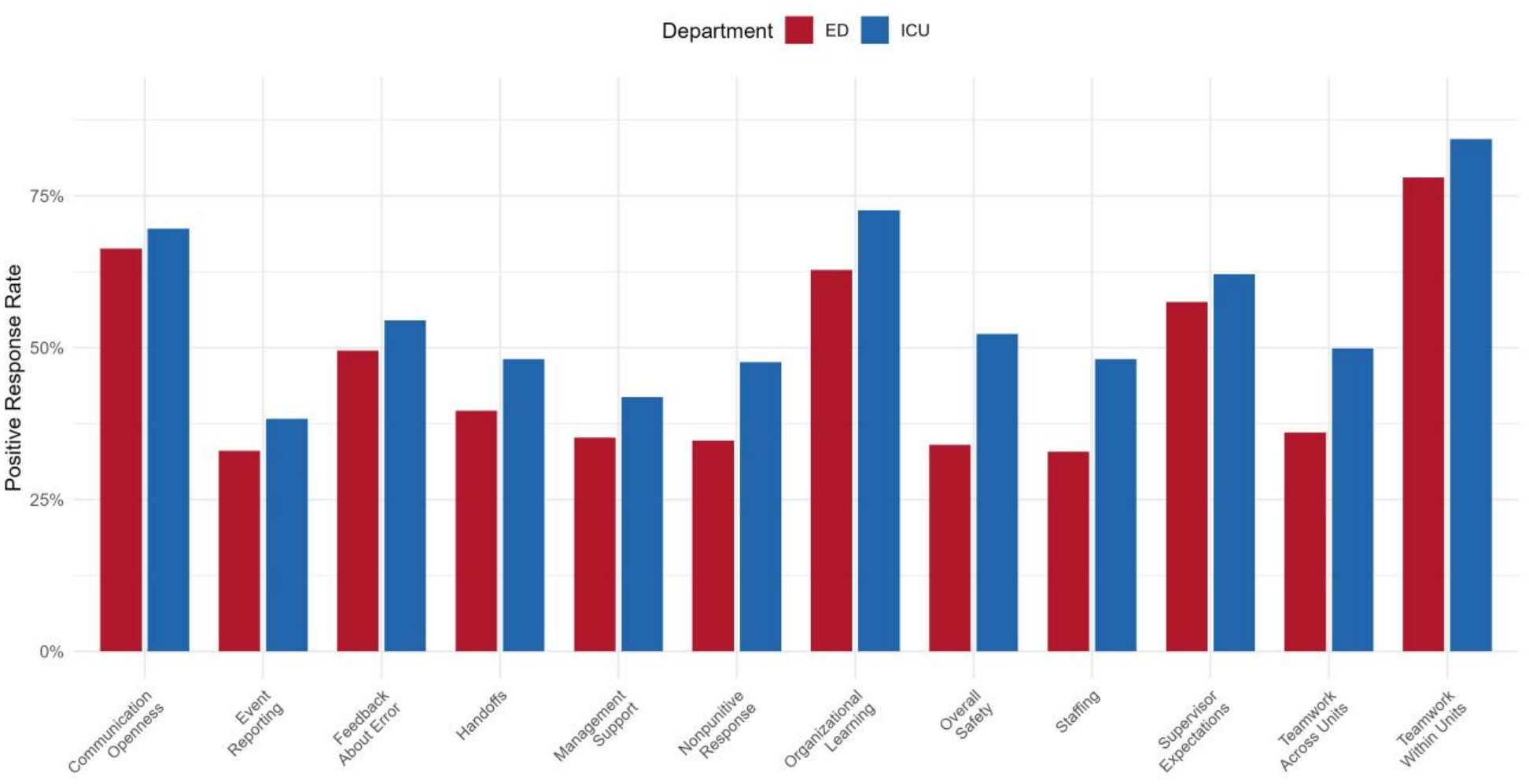
PSC comparison: ICU vs Emergency Department

### 3.5 Staff position differences

Head nurses reported the highest positive scores for Supervisor expectations (73%), Management support (57%) and Overall Safety perception (49%). Nurse aides reported more frequent event reporting (51%) than nurses (36%) and head nurses (39%).

### 3.6 Correlation analysis

Overall safety perception correlated most strongly with Supervisor expectations (r=0.54), followed by Management support (r=0.32), Nonpunitive response (r=0.30) and Staffing (r=0.30– 0.32). Frequency of event reporting correlated most strongly with Feedback about error (r=0.38), Communication openness (r=0.26), and Organizational learning (r=0.25), while Perceived staffing adequacy correlated weakly (r=0.07). The two outcome dimensions were weakly correlated (r=0.15), suggesting that they capture distinct aspects of PSC. Full correlations are shown in Supplementary Table S3.

### 3.7 Hospital-level variation and predictors

Hospital-level mean scores ranged from 2.51 to 3.41 for Overall safety perception, 2.40 to 3.44 for Perceived staffing adequacy and 2.43 to 3.48 for Management support. In adjusted mixed-effects models, Perceived staffing adequacy (OR=2.33) and Management support (OR=1.96) were associated with higher odds of positive Overall Safety perception. Management support was also associated with Frequency of event reporting (OR=1.65), whereas Perceived staffing adequacy was not (OR=0.98). Compared with ICU staff, ED staff had lower odds of positive Overall safety perception (OR=0.48) and Frequency of event reporting (OR=0.80). Model estimates are presented in Table 2, with hospital-level variation depicted in Figure 3.

**Figure 3:**
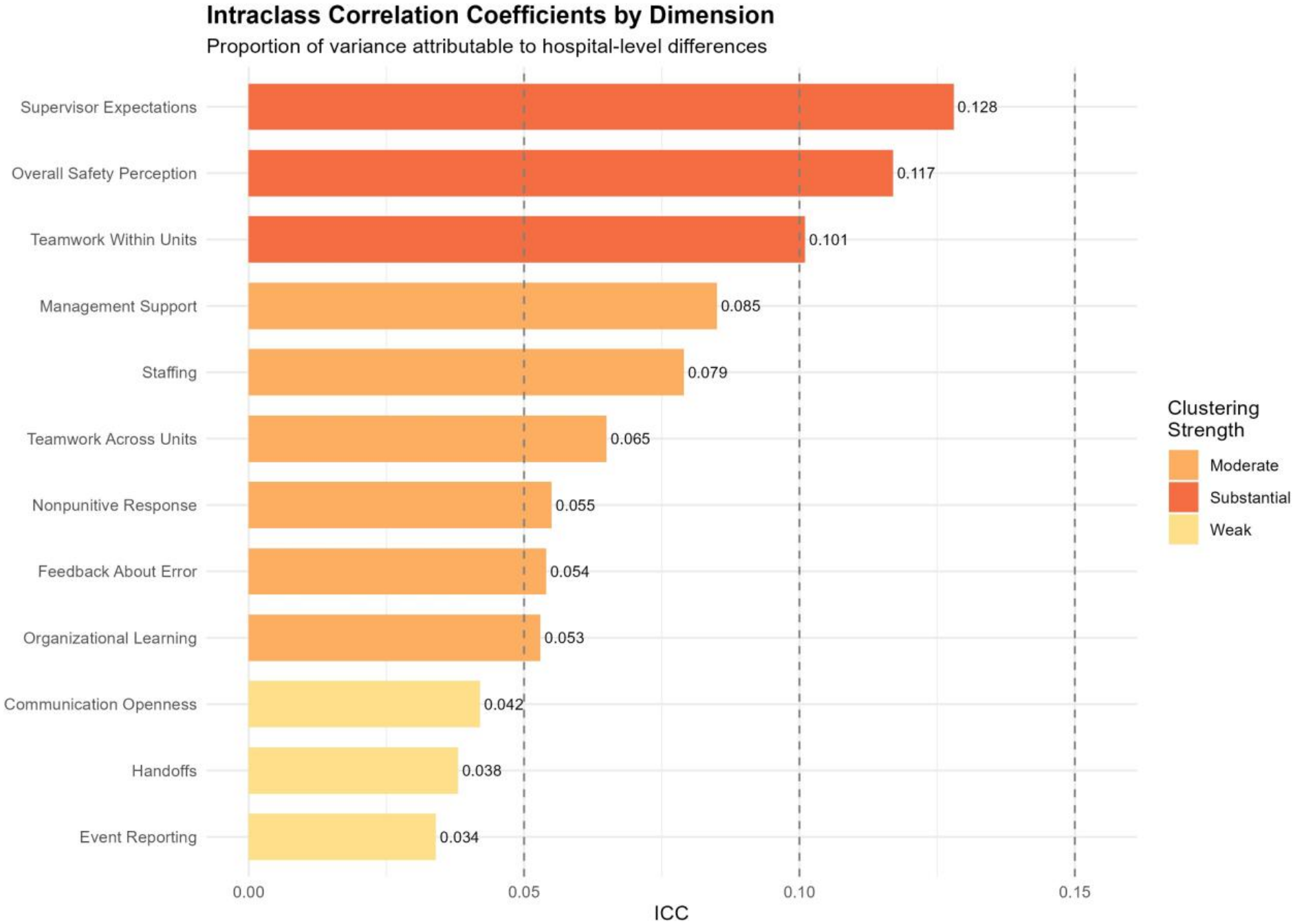
Hospital-level variation in safety culture dimensions.

**Table 2:** Mixed-Effects Logistic Regression: Predictors of PSC Outcomes.

| Predictor | Overall Safety perception (O01) OR (95% CI) | Event reporting Frequency (O02) OR (95% CI) |
|---|---|---|
| *Key Predictors* |  |  |
| Staffing adequacy (D07) | 2.33 (2.13–2.54)* | 0.98 (0.90–1.07) |
| Management support (D08) | 1.96 (1.80–2.14)* | 1.65 (1.52–1.80)* |
| Department (ref: ICU) |  |  |
| Emergency Department | 0.48 (0.44–0.53)* | 0.80 (0.73–0.87)* |
| Staff Position (ref: Nurse) |  |  |
| Head nurse | 1.07 (0.91–1.27) | 1.07 (0.91–1.25) |
| Nurse aid | 1.00 (0.80–1.25) | 1.71 (1.38–2.12)* |
| Time Period (ref: 2005–2008) |  |  |
| 2009–2014 | 1.10 (0.98–1.24) | 0.78 (0.70–0.86)* |
| 2015–2019 | 1.22 (1.08–1.38)** | 0.68 (0.60–0.76)* |
| 2020–2021 | 0.88 (0.60–1.29) | 0.61 (0.43–0.88)** |
| 2022–2024 | 0.87 (0.64–1.20) | 0.62 (0.47–0.82)* |
| *Model Fit* |  |  |
| Observations | 11,499 | 11,241 |
| Hospitals | 106 | 106 |
| Marginal *R*<sup>2</sup> | 0.122 | 0.030 |
| Conditional *R*<sup>2</sup> | 0.239 | 0.059 |
| ICC | 0.117 | 0.029 |

*Note:* OR = odds ratio; CI = confidence interval; ICC = intraclass correlation coefficient. Models include hospital as random intercept. Marginal *R*<sup>2</sup> = variance explained by fixed effects; Conditional *R*<sup>2</sup> = variance explained by fixed and random effects. \*p < 0.05, \*\* p < 0.01.

While overall Safety perception (O01) showed continuous improvement from 43% in 2005– 2008 to 60% in 2022–2024 in unadjusted analyses (Figure 1), mixed-effects regression models controlling for Perceived staffing adequacy and Management support revealed that time period effects for 2020–2021 (OR = 0.88, *p* = 0.523) and 2022–2024 (OR = 0.87, *p* = 0.399) were not statistically significant relative to baseline (Table 2). This pattern indicates that the observed temporal improvement in O01 was primarily attributable to concurrent enhancements in Perceived staffing adequacy (42% to 53%) and Management support (32% to 54%) rather than reflecting independent time-related changes in Safety perception. In other words, the improvement in Overall safety perception was largely explained by improvements in its key organizational predictors.

## 4 Discussion

### 4.1 Principal findings

This study examined two decades of PSC among nursing staff in Belgian ICUs and EDs. Five findings stand out. First, Management support, Supervisor expectations and Overall Safety perception improved, whereas Frequency of event reporting declined. Second, Perceived staffing adequacy and Management support were associated with Overall Safety perception, but only Management support was associated with Event reporting. Third, ED staff reported less positive PSC than ICU staff, even after adjustment. Fourth, substantial variation between hospitals was observed. Finally, the improvement in unadjusted Overall Safety perception was attenuated after adjustment for staffing and management support.

### 4.2 Temporal evolution and organizational predictors

The improvements in Management support (+22 percentage points), Supervisor expectations (+19 percentage points), and Overall safety perception (+17 percentage points) occurred alongside Belgium’s national quality and patient safety programme, initiated in 2007. Although causality cannot be established, these findings are consistent with Singer et al.^17^, who reported associations between supportive leadership, safety climate, and organisational performance. Perceived staffing adequacy was the strongest predictor of Overall safety perception (OR = 2.33), exceeding the association observed for Management support (OR = 1.96). This is consistent with Aiken et al.^18^, who demonstrated associations between nurse staffing and patient outcomes. Similarly, Petrino et al.^6^ identified links between inadequate ED staffing and delayed care, overcrowding, and adverse events. The absence of a significant staffing-by-department interaction suggests that the association between perceived staffing adequacy and safety perception was comparable in ICU and ED settings.

Although unadjusted Overall safety perception increased from 43% to 60%, the differences for the most recent periods were no longer statistically significant after adjustment for Perceived staffing adequacy and Management support. This suggests that improvements in these organisational factors partly account for the observed temporal trend. Nevertheless, Perceived staffing adequacy remained below 50% positive in 2022–2024. Nonpunitive response to error also remained relatively stable (42–46%), highlighting the persistent challenge of developing a blame-free culture. Previous research has linked blame-oriented cultures to psychological stress, reduced willingness to report errors, and staff turnover.^19^

### 4.3 The event reporting paradox: mechanistic insights

The decline in positive Frequency of event reporting, despite improvements in several other PSC dimensions, is an important finding. Adjusted odds of positive reporting were lower in every subsequent period than in 2005–2008. Perceived staffing adequacy was not associated with reporting behaviour (OR=0.98), whereas Management support was (OR=1.65). This suggests that the organisational factors associated with Overall safety perceptions may not be the same as those associated with reporting.

Several explanations are possible. Reporting may decline if staff do not receive feedback or perceive that reports lead to little change; the correlation between Frequency of event reporting and Feedback about error (r=0.38) is consistent with this possibility. Changes in reporting systems, including the introduction of electronic systems, may also influence reporting behaviour. Alternatively, fewer reports could reflect changes in the occurrence of reportable events. As the study did not measure actual adverse event incidence or changes in reporting systems, these explanations cannot be distinguished.

Management support was associated with both outcomes, but this association did not coincide with an increase in reporting. This highlights the importance of examining reporting processes, feedback and perceived consequences of reporting rather than assuming that improvements in general safety perceptions will automatically increase reporting. A just culture may be relevant to this relationship, particularly where staff remain concerned about blame or punitive responses^19,20.^

The finding that nurse aides had 71% higher odds of reporting (OR = 1.71) compared to nurses may reflect differences in role expectations, closer proximity to direct care activities, fewer perceived professional liability concerns, or distinct organizational pressures. This role-based difference warrants further investigation, as it may provide important insights into barriers affecting frontline nursing staff.

### 4.4 The persistent emergency department gap

ED staff reported less positive PSC than ICU staff across all 12 dimensions. The difference was particularly marked for Overall safety perception, for which ED staff had 52% lower adjusted odds of a positive score (OR=0.48). They also had lower odds of positive Frequency of event reporting (OR=0.80). These differences remained after adjustment for Perceived staffing adequacy, Management support, staff position and measurement period. This suggests that these measured factors do not fully account for the gap. Differences in patient flow, overcrowding, interruptions, workload and the unpredictability of emergency care may contribute, although these factors were not directly assessed in this study. The findings support attention to the specific working conditions of ED staff rather than relying exclusively on hospital-wide safety initiatives. Previous research has also identified staffing and overcrowding as important safety concerns in emergency care^7^.

### 4.5 Hospital-level variation and organizational influence

Hospital-level variation was evident, particularly for Supervisor expectations (ICC=0.128), Overall safety perception (ICC=0.117) and Teamwork within units (ICC=0.101). Frequency of event reporting showed less hospital-level clustering (ICC=0.034). These differences suggest that the organisational context may be more relevant to some dimensions of PSC than to others. The findings support the use of hospital-level approaches to address leadership and overall safety perceptions, while improvements in reporting may also require attention to local feedback processes, team norms and perceived consequences of reporting.

### 4.6 Strengths and limitations

The main strengths of this study are its large sample of 11,615 respondents from 106 hospitals, its 20-year observation period and the use of a validated instrument. Mixed-effects models accounted for clustering within hospitals, and sensitivity analyses restricted to hospitals participating in multiple periods showed similar trends.

Several limitations should be considered. First, hospital participation varied across periods. Only nine hospitals participated in both 2005–2008 and 2022–2024, so observed trends may partly reflect changes in hospital composition. Although sensitivity analyses produced similar findings, they cannot eliminate this possibility. Second, the samples in 2020–2021 and 2022–2024 were considerably smaller than in earlier periods, reducing the precision of estimates. Third, response rates specifically for nursing staff could not be calculated, and non-response bias cannot be excluded.

Fourth, the repeated cross-sectional design does not permit causal conclusions about the associations between staffing, management support and PSC. Fifth, the study relied on self-reported perceptions rather than objective patient safety outcomes. Finally, the models explained relatively little variance in Event reporting (conditional R^2^=0.059), suggesting that other factors, such as feedback, communication openness and perceived consequences of reporting, may be important.

### 4.7 Implications for practice, policy, and research

The findings underline the importance of staffing adequacy and management support for positive safety perceptions. However, improvements in these areas alone may not address declining Event reporting. Hospitals should therefore examine whether staff receive timely feedback and whether reporting is perceived as safe and worthwhile.

The persistent differences between EDs and ICUs indicate a need for interventions that account for the specific pressures of emergency care, including unpredictable patient flows and competing demands. National benchmarking can support hospitals in identifying areas for improvement and sharing effective practices.

Future research should link PSC measures to objective patient outcomes, investigate the role of feedback and communication in Event reporting, and explore differences between professional groups and clinical settings. Studies following the same hospitals over time would help distinguish changes within hospitals from changes in participation.

## 5 Conclusion

Between 2005 and 2024, several dimensions of PSC among nursing staff in Belgian ICUs and EDs improved, particularly Management support, Supervisor expectations and Overall safety perception. In contrast, Frequency of event reporting declined. Perceived staffing adequacy and Management support were associated with Overall safety perception, while only Management support was associated with Frequency of event reporting.

ED staff consistently reported less positive PSC than ICU staff, and substantial variation between hospitals remained. These findings highlight the need to sustain efforts to improve staffing and management support while addressing reporting processes and the specific challenges of emergency care. Further research should examine the factors underlying declining frequency of event reporting and link staff perceptions to objective patient safety outcomes.

## Supporting information

Descriptive Statistics for Patient Safety Culture Dimensions

Correlation Matrix of Patient Safety Culture Dimensions (Pearson r)

R Code for Evolution of PSC IC and ED Mixed-Effects Analysis

Intraclass Correlation Coefficients for Patient Safety Culture Dimensions

## Data Availability

The data analysed in this study were obtained from the Belgian national Hospital Survey on Patient Safety Culture (HSOPSC) benchmark database, managed by Hasselt University. The individual-level data are not publicly available due to confidentiality and data-sharing restrictions. Summary statistics and aggregated results supporting the main findings are provided in the manuscript and its supplementary materials.

