## Supplementary material for "Evolution of Patient Safety Culture Among Nursing Staff in Intensive Care and Emergency Departments in Belgian Hospitals (2005-2024)": Descriptive Statistics for Patient Safety Culture Dimensions

### Table S2: Descriptive Statistics for Patient Safety Culture Dimensions

| Dimension | Description | N | Mean | SD | Median | % Positive |
| --- | --- | --- | --- | --- | --- | --- |
| Unit-Level Dimensions | | | | | | |
| D01 | Supervisor/Manager Expectations and Actions | 11,612 | 3.22 | 0.54 | 3.25 | 60.4 % |
| D02 | Organizational Learning—Continuous Improvement | 11,592 | 3.41 | 0.61 | 3.33 | 69.6 % |
| D03 | Teamwork Within Units | 11,597 | 3.66 | 0.64 | 3.75 | 82.0 % |
| D04 | Communication Openness | 11,587 | 3.48 | 0.71 | 3.67 | 68.5 % |
| D05 | Feedback and Communication About Error | 11,585 | 3.20 | 0.82 | 3.33 | 52.7 % |
| D06 | Nonpunitive Response to Error | 11,541 | 3.02 | 0.75 | 3.00 | 43.1 % |
| D07 | Staffing | 11,596 | 2.99 | 0.70 | 3.00 | 42.6 % |
| Hospital-Level Dimensions | | | | | | |
| D08 | Hospital Management Support for Patient Safety | 11,571 | 2.97 | 0.75 | 3.00 | 39.5 % |
| D09 | Teamwork Across Hospital Units | 11,579 | 3.03 | 0.63 | 3.00 | 44.9 % |
| D10 | Hospital Handoffs and Transitions | 11,578 | 3.06 | 0.67 | 3.00 | 45.0 % |
| Outcome Dimensions | | | | | | |
| O01 | Overall Perceptions of Patient Safety | 11,544 | 3.05 | 0.54 | 3.00 | 45.3 % |
| O02 | Frequency of Events Reported | 11,281 | 2.94 | 0.93 | 3.00 | 36.2 % |

*Note:* Mean scores on a 5-point Likert scale (1 = strongly disagree/never to 5 = strongly agree/always).
% Positive indicates the proportion of respondents with mean dimension score $> 3$.
