## Supplementary material for "Evolution of Patient Safety Culture Among Nursing Staff in Intensive Care and Emergency Departments in Belgian Hospitals (2005-2024)": Correlation Matrix of Patient Safety Culture Dimensions (Pearson r)

### Table S3: Correlation Matrix of Patient Safety Culture Dimensions (Pearson $r$)

| | D01 | D02 | D03 | D04 | D05 | D06 | D07 | D08 | D09 | D10 | O01 | O02 |
|---|---|---|---|---|---|---|---|---|---|---|---|---|
| D01 | 1.00 | 0.35 | 0.18 | 0.34 | 0.39 | 0.23 | 0.09 | 0.29 | 0.22 | 0.18 | 0.54 | 0.18 |
| D02 | 0.35 | 1.00 | 0.36 | 0.38 | 0.48 | 0.27 | 0.21 | 0.39 | 0.30 | 0.24 | 0.24 | 0.25 |
| D03 | 0.18 | 0.36 | 1.00 | 0.37 | 0.30 | 0.29 | 0.20 | 0.21 | 0.28 | 0.22 | 0.12 | 0.15 |
| D04 | 0.34 | 0.38 | 0.37 | 1.00 | 0.56 | 0.41 | 0.22 | 0.32 | 0.28 | 0.28 | 0.21 | 0.26 |
| D05 | 0.39 | 0.48 | 0.30 | 0.56 | 1.00 | 0.25 | 0.18 | 0.36 | 0.29 | 0.28 | 0.24 | 0.38 |
| D06 | 0.23 | 0.27 | 0.29 | 0.41 | 0.25 | 1.00 | 0.32 | 0.30 | 0.28 | 0.28 | 0.30 | 0.16 |
| D07 | 0.09 | 0.21 | 0.20 | 0.22 | 0.18 | 0.32 | 1.00 | 0.29 | 0.22 | 0.24 | 0.30 | 0.07 |
| D08 | 0.29 | 0.39 | 0.21 | 0.32 | 0.36 | 0.30 | 0.29 | 1.00 | 0.40 | 0.31 | 0.32 | 0.19 |
| D09 | 0.22 | 0.30 | 0.28 | 0.28 | 0.29 | 0.28 | 0.22 | 0.40 | 1.00 | 0.56 | 0.25 | 0.19 |
| D10 | 0.18 | 0.24 | 0.22 | 0.28 | 0.28 | 0.28 | 0.24 | 0.31 | 0.56 | 1.00 | 0.27 | 0.21 |
| O01 | 0.54 | 0.24 | 0.12 | 0.21 | 0.24 | 0.30 | 0.30 | 0.32 | 0.25 | 0.27 | 1.00 | 0.15 |
| O02 | 0.18 | 0.25 | 0.15 | 0.26 | 0.38 | 0.16 | 0.07 | 0.19 | 0.19 | 0.21 | 0.15 | 1.00 |

*Note:* Bold values indicate strongest correlations with outcome dimensions (O01, O02). All correlations with $|r| > 0.10$ are statistically significant at $p < 0.001$ given the large sample size (N>11,000).
