## Supplementary material for "Evolution of Patient Safety Culture Among Nursing Staff in Intensive Care and Emergency Departments in Belgian Hospitals (2005-2024)": R Code for Evolution of PSC IC and ED Mixed-Effects Analysis

### Appendix C: R Code for Evolution of PSC IC and ED Mixed-Effects Analysis

Description. This appendix provides the complete, reproducible R analysis pipeline used to examine the longitudinal evolution of patient safety culture in Belgian hospitals (2005–2024), including data preparation, dimension score construction, intraclass correlation analysis, mixed-effects regression modeling, visualization, and reproducibility diagnostics.

```r
# =========================================================
# PATIENT SAFETY CULTURE EVOLUTION IN BELGIAN HOSPITALS (2005-2024)
# Complete Analysis Pipeline for Manuscript
# ======================================================= #
# This script provides a complete, reproducible analysis pipeline for examining
# patient safety culture evolution in Belgian ICU and ED departments using
        the
# AHRQ Hospital Survey on Patient Safety Culture (HSOPSC).
#
# R Version: 4.2.1+
#
# ==============================================================

# ==============================================================
# 0. SETUP AND PACKAGE INSTALLATION
# ============================================================= if

(!require("pacman")) install.packages("pacman")

pacman::p_load( data.table, dplyr, tidyr, lme4, lmerTest, performance, emmeans,
    marginaleffects, ggplot2, gridExtra, patchwork, RColorBrewer, scales, sjPlot,
    knitr, kableExtra, car, e1071
)

options(scipen = 999) set.seed(42)

dir.create("./output", showWarnings = FALSE, recursive = TRUE) dir.create("./output/figures", showWarnings =
FALSE, recursive = TRUE) dir.create("./output/tables", showWarnings = FALSE, recursive = TRUE)

# ======================================================
# 1. DATA IMPORT
# =======================================================

measurement <- as.data.table(readRDS("./data/measurement.rds")) hospital        <-
as.data.table(readRDS("./data/hospital.rds")) ahrq          <-
as.data.table(readRDS("./data/ahrq.rds"))
```

```r
# ======================================================= # 2. DATA
PREPARATION
# =======================================================

ahrq_merged <- merge( ahrq, hospital[, .(Hospcode, Type, Statuut, Provincie, Regio)],
  by = "Hospcode", all.x = TRUE
)

item_cols <- c( paste0("A", 1:18), paste0("B", 1:4), paste0("C", 1:6), paste0("D",
  1:3), "E1", paste0("F", 1:11), "G1"
)

for (col in item_cols) { if (col %in% names(ahrq_merged)) {
  ahrq_merged[get(col) == 0, (col) := NA]
  }
}

analysis_data <- ahrq_merged[
  Regio != "Groothertogdom Luxemburg" & Type == "AZ" &
  H4 %in% c(1,2,3) &
  A0 %in% c(7,8)
]

# ==================================================== # 3.
VARIABLE CREATION
# ====================================================

analysis_data[, department := factor(ifelse(A0 == 7, "ICU", "ED"), levels = c("ICU","ED"))
]

analysis_data[, time_period := factor(fcase(
    Year >= 2005 & Year <= 2008, "2005-2008",
    Year >= 2009 & Year <= 2014, "2009-2014",
    Year >= 2015 & Year <= 2019, "2015-2019",
    Year >= 2020 & Year <= 2021, "2020-2021",
    Year >= 2022 & Year <= 2024, "2022-2024"
  ), levels = c("2005-2008","2009-2014","2015-2019","2020-2021","2022-2024
     "))
]

# ======================================================== # 4.
DIMENSION SCORE CALCULATION
# ========================================================

reverse_items <- c("A5","A7","A8","A10","A12","A14","A15","A16","A17",
                           "C6","F2","F3","F5","F6","F7","F9","F11")
```

```r
for (item in reverse_items) { analysis_data[, (item) := 6 -
    get(item)]
}

analysis_data[, D07 := rowMeans(cbind(A2,A5,A7,A14), na.rm=TRUE)] analysis_data[, D08 :=
rowMeans(cbind(F1,F8,F9), na.rm=TRUE)] analysis_data[, O01 := rowMeans(cbind(A10,A15,A17,A18),
na.rm=TRUE)]

analysis_data[, D07_pos := as.integer(D07 > 3)] analysis_data[, D08_pos := as.integer(D08
> 3)] analysis_data[, O01_pos := as.integer(O01 > 3)] saveRDS(analysis_data,
"./data/analysis_final_prepared.rds")

# ========================================================== # 5. MIXED-
EFFECTS MODEL
# ==========================================================

model_o01 <- glmer(
    O01_pos ~ D07_pos + D08_pos + department + time_period + (1 | Hospcode), data = analysis_data,
    family = binomial, control = glmerControl(optimizer="bobyqa", optCtrl=list(maxfun=100000))
) summary(model_o01)

# ============================================================ # SESSION
INFORMATION
# ============================================================ sessionInfo()
```

Listing 1: Complete R analysis pipeline for patient safety culture evolution in Belgian hospitals
