## Supplementary material for "Evolution of Patient Safety Culture Among Nursing Staff in Intensive Care and Emergency Departments in Belgian Hospitals (2005-2024)": Intraclass Correlation Coefficients for Patient Safety Culture Dimensions

### Table S1: Intraclass Correlation Coefficients for Patient Safety Culture Dimensions

| Dimension | ICC | Var_Hospital | N_Respondents | vg_Cluster_Size | Design_Effect | Interpretation |
| --- | --- | --- | --- | --- | --- | --- |
| D01 Supervisor/manager expectations and actions promoting patient safety | 0.128 | 0.483 | 11,612 | 109.5 | 14.9 | Substantial |
| D02 Organizational learning—Continuous improvement | 0.053 | 0.183 | 11,592 | 109.4 | 6.71 | Moderate |
| D03 Teamwork within units | 0.101 | 0.369 | 11,597 | 109.4 | 11.94 | Substantial |
| D04 Communication openness | 0.042 | 0.145 | 11,587 | 109.3 | 5.57 | Weak |
| D05 Feedback and communication about error | 0.054 | 0.186 | 11,585 | 109.3 | 6.81 | Moderate |
| D06 Nonpunitive response to error | 0.055 | 0.192 | 11,541 | 108.9 | 6.94 | Moderate |
| D07 Staffing | 0.079 | 0.282 | 11,596 | 109.4 | 9.55 | Moderate |
| D08 Hospital management support for patient safety | 0.085 | 0.306 | 11,571 | 109.2 | 10.21 | Moderate |
| D09 Teamwork across hospital units | 0.065 | 0.231 | 11,579 | 109.2 | 8.09 | Moderate |
| D10 Hospital handoffs and transitions | 0.038 | 0.129 | 11,578 | 109.2 | 5.08 | Weak |
| O01 Overall perceptions of safety | 0.117 | 0.434 | 11,544 | 108.9 | 13.58 | Substantial |
| O02 Frequency of Event reporting | 0.034 | 0.115 | 11,281 | 106.4 | 4.55 | Weak |

*Note:* ICC = intraclass correlation coefficient; Var_Hospital = variance attributable to hospital. Residual variance was constant across models (Var_Residual = 3.29). All models included 106 hospitals and successfully converged. Avg_Cluster_Size = average number of respondents per hospital.
